# Immune–Kynurenine Transcriptional Coupling in Major Depressive Disorder With and Without Generalized Anxiety Disorder: A Whole-Blood Transcriptomic Analysis

**DOI:** 10.64898/2026.12.11.26369919

**Authors:** Masaru Tanaka, Vitor E. Valenti, Rosa Direito, Kátia Portero Sloan, Anupam Bishayee, Simone Battaglia, Sophia Ferreira, Sandro Massao Hirabara, Elen Landgraf Guiguer, Adriano Cressoni Araújo, Eduardo F. B. Chagas, Karina Quesada, Tânia Pithon-Curi, Mario Hiroyuki Hirata, Maria Angélica Miglino, László Vécsei, Rui Curi, Sandra Maria Barbalho

## Abstract

Immune dysregulation and altered kynurenine metabolism are implicated in major depressive disorder (MDD), but whether comorbid generalized anxiety disorder (GAD) modifies their transcriptional association remains unclear. Using publicly available whole-blood transcriptomic data (GSE98793), we screened transcripts representing eight kynurenine-pathway genes for detectability and probe specificity, retaining kynurenine 3-monooxygenase (KMO) and kynureninase (KYNU). Independent quality control, sequence-level probe screening, and expression normalization enabled construction of a 122-gene interferon-γ (IFN-γ) response score and a nonoverlapping KMO–KYNU transcriptional score across 189 participants. Multivariable regression with heteroscedasticity-consistent inference tested whether GAD modified the association among 126 participants with MDD. Higher IFN-γ response scores were associated with higher KMO–KYNU scores in participants without GAD (β = 0.362, 95% confidence interval [CI] 0.115 to 0.610, P = 0.004) and with GAD (β = 0.475, 95% CI 0.210 to 0.741, P < 0.001). The primary interaction was not statistically significant (β = 0.113, 95% CI −0.211 to 0.437, P = 0.492). The pooled interaction estimate remained positive across technical sensitivity analyses, although batch-specific estimates varied. Exploratory adjustment for transcriptome-derived cell-type enrichment attenuated both subgroup associations. Examining interindividual transcriptional covariation offers a complementary approach to conventional differential-expression analysis. Independent replication incorporating direct measurements of leukocyte composition, cytokines, and kynurenine metabolites is needed to clarify the biological significance of the observed immune–kynurenine transcriptional association.

## 1. Introduction

Major depressive disorder (MDD) frequently co-occurs with generalized anxiety disorder (GAD), yet the biological features that distinguish patients with both disorders from those with depression alone remain poorly characterized (Kalin, 2020; Ter Meulen et al., 2021). Longitudinal epidemiological data indicate that major depressive episodes and GAD predict the subsequent onset of one another, with partly distinct risk factors (Kalin, 2020; Kessler et al., 2008; Ter Meulen et al., 2021). This clinical overlap is relevant to immunopsychiatry because immune alterations observed in depression may vary with anxiety comorbidity (Chen, 2022; Ter Meulen et al., 2021). Peripheral blood transcriptomic studies have identified differences in the expression of immune-related genes in MDD, including changes involving both innate and adaptive immune responses (Leday et al., 2018). Whether comorbid GAD is associated with differences in the coordination of immune and metabolic transcriptional programs within MDD remains less well understood.

The kynurenine pathway, one of the major branches of tryptophan metabolism alongside the serotonin–melatonin and gut microbial indole pathways (Supplementary Figure S1), links immune signaling to tryptophan metabolism (Szabó et al., 2025; Tanaka et al., 2024; Tanaka and Vécsei, 2026). Interferon-γ (IFN-γ) can induce indoleamine 2,3-dioxygenase 1 (IDO1), which initiates the conversion of tryptophan to kynurenine (Haroon et al., 2020). Downstream of kynurenine, kynurenine 3-monooxygenase (KMO) catalyzes the formation of 3-hydroxykynurenine, and kynureninase (KYNU) converts 3-hydroxykynurenine to 3-hydroxyanthranilic acid. These enzymes contribute to a metabolic route leading to quinolinic acid. KMO expression and downstream kynurenine metabolite concentrations increase in human monocytes exposed to IFN-γ, whereas lymphocytes show a different response (Jones et al., 2015). Both KMO and KYNU transcripts are also inducible in human monocyte-derived macrophages exposed to interferon-α (Ahmed et al., 2018), indicating that their regulation is not necessarily specific to IFN-γ. Clinical studies have linked peripheral inflammation to changes in circulating and cerebrospinal fluid kynurenine metabolites in depression and during therapeutic interferon exposure (Haroon et al., 2020; Raison et al., 2010).

The transcriptional regulation of kynurenine pathway enzymes in clinical depression is less clear. Hughes et al. (2012) observed inflammatory alterations without corresponding case-control differences in KMO or KYNU expression (Hughes et al., 2012). A subsequent study using quantitative polymerase chain reaction examined kynurenine enzyme transcripts in patients with depression and explored their relationships with inflammatory and glucocorticoid-related markers; differences in enzyme expression between cases and controls did not remain significant after statistical adjustment (Ryan et al., 2024). Changes in mean expression, however, do not establish how closely immune and kynurenine-related transcripts covary across individuals within a diagnostic group. Analyzing such covariation may help characterize the relationship between these two biological processes even when average transcript levels are similar.

There are reasons to examine this relationship in the context of anxiety. In a community study, symptoms of GAD were associated with alterations in blood immune-related transcription, particularly in men (Wingo and Gibson, 2015). Among patients with MDD, anxious distress has been associated with increased cytokine production following ex vivo lipopolysaccharide stimulation, without a corresponding association with basal inflammatory markers (Gaspersz et al., 2017b). Although anxious distress is not synonymous with diagnosed GAD, these findings raise the possibility that anxiety-related clinical heterogeneity is reflected in immune regulation. They provide a rationale for testing whether diagnosed GAD is associated with the strength of immune–kynurenine transcriptional coupling within MDD, without presuming the direction of any difference.

The publicly available whole-blood microarray dataset GSE98793 is suitable for this question because it includes clinically characterized individuals with MDD with and without GAD, as well as healthy controls (Chaturvedi and Singh, 2026; Koyimadatha and Anand, 2024; Wang et al., 2019). The original analysis focused on reproducible case-control differences in immune transcription (Leday et al., 2018). Subsequent studies have used the dataset to examine disease-associated gene networks (Tang et al., 2025; Wang et al., 2019; Zhang et al., 2020) and relationships between endothelial signatures and coexpression modules, including comparisons by anxiety comorbidity (Chaturvedi and Singh, 2026). These analyses leave a more specific question unresolved: whether the relationship between IFN-γ response-associated gene expression and a defined downstream kynurenine enzyme expression score differs between the two MDD subgroups (Koyimadatha and Anand, 2024; Meier et al., 2026; Mostafavi et al., 2014). The present study addresses this question through a targeted secondary analysis rather than genome-wide biomarker discovery (Erady et al., 2026; Sforzini et al., 2025).

The primary objective was to estimate the difference in the association between IFN-γ response-related transcription and KMO–KYNU expression in individuals with MDD with and without comorbid GAD. A technically filtered, 122-gene subset of the Hallmark IFN-γ response gene set (Liberzon et al., 2015) was used to construct the immune score, and a separate two-gene score represented KMO and KYNU expression. Neither KMO nor KYNU was included in the immune signature. The primary hypothesis was that the slope relating the IFN-γ response score to the KMO–KYNU score would differ between the two MDD groups after adjustment for age, sex and processing batch. The hypothesis was evaluated using a two-sided interaction test. Group-specific associations and their sensitivity to technical analysis choices were also examined. In this study, transcriptional coupling refers to between-individual covariation of expression scores; it does not imply causal regulation, enzyme activity or metabolic flux (Ryan et al., 2024; Sun et al., 2026b).

## 2. Materials and Methods

To investigate the relationship between inflammation-related and kynurenine-pathway transcription in MDD, we followed a stepwise analytical approach (Supplementary Figure S2). We first reconstructed the participant records and independently assessed the quality of the original whole-blood microarray data to ensure reliable comparisons. We then screened transcripts representing eight kynurenine-pathway genes and a curated IFN-γ response gene set, selecting technically suitable measurements to construct two nonoverlapping transcriptional scores. Healthy controls contributed to score standardization and descriptive analyses, whereas the primary association analysis focused on participants with MDD. We next examined whether the relationship between the IFN-γ response score and KMO–KYNU expression differed according to comorbid GAD, accounting for demographic and technical factors. Finally, we assessed the sensitivity of the findings to alternative analytical choices, processing batches, and estimated blood-cell composition. This sequence was designed to distinguish potentially meaningful transcriptional associations from technical variability and differences in cellular composition.

### 2.1. Study design and data source

This retrospective, cross-sectional study examined whether comorbid GAD modifies the association between IFN-γ response-related transcription and kynurenine pathway gene expression in major depressive disorder (MDD). Raw Affymetrix CEL-format probe-intensity files and associated sample metadata were obtained from the publicly available Gene Expression Omnibus (GEO) dataset GSE98793, generated from whole-blood samples in the GSK–HiTDiP cohort using the Human Genome U133 Plus 2.0 GeneChip platform (Huang et al., 2026; Leday et al., 2018; Wang et al., 2019). The deposited dataset comprises 192 arrays, with 64 healthy controls, 64 individuals with MDD without an anxiety disorder, and 64 individuals with MDD and comorbid GAD. Diagnostic categories were obtained from the source study and GEO metadata. Comorbid GAD was ascertained using the Mini-International Neuropsychiatric Interview (Sheehan et al., 1998). The deposited samples were distributed across two processing batches.

Sample accessions, diagnostic categories, age, reported sex, and processing batch were reconciled at the individual-array level using GEO sample identifiers. A unique sample manifest was established before statistical modeling. The original publication reported an analysis of 170 individuals after quality control; individual exclusion identities were not available in the records used here. Therefore, the present analysis used an independently quality-controlled cohort rather than attempting to reproduce the original analytic sample. Healthy controls contributed to the reference distribution for score construction and to descriptive cohort summaries. The primary inferential analysis was restricted to participants with MDD.

### 2.2. Microarray quality control and expression preprocessing

Technical quality assessment was performed without reference to diagnostic group or clinical associations. Probe-level models were used to generate relative log expression (RLE) and normalized unscaled standard error (NUSE) summaries (Bolstad et al., 2005). Exploratory screening used global and within-batch ranks for RLE and NUSE summaries. Spatial probe-level weights and residuals were reviewed against unflagged arrays to distinguish substantial localized technical artifacts from less pronounced or diffuse variation (McCall et al., 2011). The final quality-control (QC) manifest records six arrays identified for exclusion or additional sensitivity analysis. Exploratory review priorities were not themselves the final exclusion rule. The exact rule for selecting these six arrays from the exploratory review list could not be recovered from the available analysis record; the final accession-level decisions are provided to permit reproduction of cohort membership. Three arrays were excluded because of substantial spatial abnormalities. Three additional flagged arrays were retained in the primary cohort but excluded in the strict quality-control sensitivity analysis. The primary reference cohort thus comprised 189 arrays (63 controls, 62 MDD without anxiety disorder, and 64 MDD with GAD); the strict cohort comprised 186 arrays, and the unrestricted cohort comprised all 192 deposited arrays. In a subsequent technical replay, probe-level models were refitted to the 192 raw arrays and the recorded QC metrics and signed residual patterns were compared with archived outputs. This retrospective comparison did not reconstruct the original selection chronology.

Raw CEL files from the primary cohort were jointly processed by robust multi-array average (RMA) using the affy package (Gautier et al., 2004; Irizarry et al., 2003). Background correction, quantile normalization, and median-polish summarization produced log₂-scale expression estimates for 54,675 probe sets. No diagnosis-specific normalization or post hoc expression-level batch correction was applied; batch was included in the regression models. Sample identities and expression matrix dimensions were checked after normalization. Microarray Suite 5.0 (MAS5) detection calls were generated separately from RMA expression values to assess probe-set detectability (Liu et al., 2002). For each detection screen, the proportion of arrays classified as Present was calculated within each relevant processing batch and across the relevant reference cohort.

### 2.3. Construction of the IFN-γ response signature

The human Hallmark interferon gamma response gene set (HALLMARK_INTERFERON_GAMMA_RESPONSE; Molecular Signatures Database (MSigDB) identifier M5913, release 2026.1.Hs) was obtained using msigdbr (Liberzon et al., 2015). Of the 200 reference genes, IDO1 was excluded before probe selection because it was part of the initially considered kynurenine pathway outcome. Although the final outcome was restricted to KMO and KYNU, IDO1 was not reintroduced into the immune signature, preserving the separation between the original feature definitions. The final IFN-γ signature was also verified to be disjoint from KMO and KYNU. Candidate Affymetrix probe sets were mapped to the signature using GPL570 annotation and the hgu133plus2.db package. Probe sets mapping to more than one Entrez gene or designated as cross-hybridizing by the _x_at suffix were excluded. Probe sets were subsequently required to be called Present by MAS5 in at least 80% of the retained arrays in each batch. This screening yielded 260 probe sets representing 154 genes.

Probe specificity was evaluated using the constituent perfect-match 25-mer oligonucleotide sequences from hgu133plus2probe. Short nucleotide sequences were aligned against the Ensembl release 116 human reference genome (GRCh38.p14 primary assembly) and complementary DNA reference sequences using BLAST+ (blastn-short; Camacho et al., 2009). The screening used ungapped alignments, a word size of seven, no DUST filtering, and an expectation-value threshold of 1000. Near-full-length matches were screened at a minimum of 96% sequence identity and 96% query coverage. Genomic matches were interpreted with respect to annotated gene coordinates and strand. A probe set was eligible when at least 80% of its constituent probes had an exact intended-target match in either reference and no constituent probe had a detected qualifying off-target match in either reference. Among eligible probe sets mapping to the same gene, the representative probe set was selected using descending intended-target match proportion, descending minimum batch-specific Present rate, descending pooled Present rate, and ascending probe-set identifier as a reproducible tie-breaker. These criteria yielded one representative probe set for each of 122 genes. All selections were based on technical properties rather than associations with the clinical groups or study outcome.

For each selected probe set, RMA expression was standardized across the full primary reference cohort by subtracting its mean and dividing by its sample standard deviation. The unweighted arithmetic mean of the 122 standardized expression values was then calculated for each individual and itself standardized across the same reference cohort. Thus, the IFN-γ response signature score denotes relative expression of IFN-γ response-associated genes, rather than a direct measure of circulating IFN-γ or cytokine signaling activity.

### 2.4. Construction of the KMO–KYNU transcriptional score

Eight genes were initially considered for the kynurenine pathway outcome: IDO1, IDO2, TDO2, KMO, KYNU, AADAT, HAAO, and QPRT. Candidate probe sets were assessed for annotation specificity, sequence-level target specificity, MAS5 detectability across the deposited arrays and both processing batches, and concordance between probe sets targeting the same gene (Supplementary Data S1). IDO1 showed limited and batch-dependent detectability; IDO2 and AADAT were undetected, and TDO2 and HAAO were rarely detected. QPRT candidates exhibited annotation ambiguity, poor or inconsistent detectability, or both. The cross-hybridizing KMO probe 205306_x_at was excluded despite high detection; KYNU 204385_at was excluded following a recorded pseudogene-related specificity concern, although its original sequence-alignment evidence was unavailable for independent verification, and QPRT 1568964_x_at was excluded because of conflicting SPN annotation and potential cross-reactivity. Supplementary Data S1 provides the 19-probe detection and annotation audit, together with the final probe-selection decisions and documented technical limitations. Based on these technical considerations, the outcome was narrowed to two genes with adequate technical support: KMO and kynureninase (KYNU). The retained probe sets were 205307_s_at and 211138_s_at for KMO and 210663_s_at and 217388_s_at for KYNU.

The two standardized RMA probe-set values for each gene were averaged, and each gene-level average was standardized across the primary reference cohort. The KMO–KYNU transcriptional score was then constructed by equally weighting the standardized KMO and KYNU gene scores and standardizing their mean. The same 189-array reference distribution was used for all standardization steps in the primary analysis. The resulting score summarizes the relative expression of KMO and KYNU as an equally weighted composite. It does not, by itself, establish coexpression or coordinated regulation of the two genes.

### 2.5. Primary statistical analysis

The primary estimand was the difference in the association between the IFN-γ response score and the KMO–KYNU transcriptional score in participants with MDD and comorbid GAD compared with those with MDD without an anxiety disorder. An ordinary least-squares linear regression model was fitted to the 126 participants with MDD in the primary quality-controlled cohort. The dependent variable was the standardized KMO–KYNU score. Independent variables were the standardized IFN-γ response score, GAD status, their interaction, age, sex, and processing batch. GAD status was coded 0 for MDD without an anxiety disorder and 1 for MDD with GAD. Age was centered at its mean in the primary MDD sample; female sex and batch 1 were the reference categories.

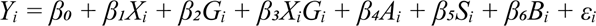

Here, Yᵢ is the KMO–KYNU score, Xᵢ is the IFN-γ response score, Gᵢ is GAD status, and Aᵢ, Sᵢ, and Bᵢ denote centered age, sex, and batch, respectively. The interaction coefficient β₃ represents the difference between the two GAD-stratified slopes for X. Heteroscedasticity-consistent type 3 (HC3) covariance estimates were used for inference (MacKinnon and White, 1985). Two-sided tests and 95% confidence intervals were calculated using the residual degrees of freedom. The primary interaction was evaluated at a significance level of 0.05 without multiplicity adjustment because it constituted a single primary hypothesis. Group-specific slopes were derived as β₁ and β₁ + β₃, respectively, with their standard errors and confidence intervals calculated from the same robust covariance matrix. The interaction test, rather than a comparison of the statistical significance of the individual slopes, was used to assess effect modification (Nieuwenhuis et al., 2011). Sample size was fixed by the available cohort and technical inclusion criteria; precision was assessed through confidence intervals rather than observed post hoc power.

Age, sex, batch, and the required expression scores were complete for the primary MDD analytic sample; no imputation was performed. Medication exposure, smoking, body mass index, and symptom severity were not included in the model because harmonized covariates suitable for adjustment were not established. The model estimates are interpreted as conditional cross-sectional associations, not causal effects. Measured leukocyte counts were not available; transcriptome-derived cell enrichment estimates were examined separately as an exploratory sensitivity analysis.

### 2.6. Secondary and sensitivity analyses

Two secondary models examined the standardized KMO and KYNU gene scores separately, retaining the same predictor, interaction, covariates, reference scaling, and HC3 inference as the primary model. The two gene-specific interaction P values were adjusted using the Holm procedure (Holm, 1979); unadjusted and adjusted values were retained.

Sensitivity analyses addressed technical and analytic dependence of the primary interaction estimate. First, the model was repeated after exclusion of all six initially flagged arrays (123 MDD participants), using the primary normalized expression matrix and reference scaling. Second, the strict cohort (186 arrays) and unrestricted cohort (192 arrays) were each subjected to separate joint RMA processing. The locked gene and probe-set rosters were retained, and all scores were reconstructed using the corresponding cohort-specific reference means and standard deviations before fitting the MDD models (n = 123 and n = 128, respectively). Third, batch-specific models were fitted using the primary scores, adjusting for age and sex within each batch. These models assessed internal between-batch consistency and were not treated as independent cohort replications.

Fourth, probe dependence of the KMO–KYNU score was examined using each of the four possible combinations of one retained KMO probe set and one retained KYNU probe set. For each combination, standardized probe-set values were equally weighted and the resulting score was standardized using the primary reference cohort. Fifth, within-gene probe-set concordance was assessed in each batch among eligible IFN-γ signature probe sets using Spearman correlation. A gene was flagged if any eligible within-gene probe pair had a correlation below 0.30 in either batch. Genes represented by only one eligible probe set could not be assessed for concordance and were not excluded for that reason alone. The IFN-γ score was recalculated after removal of the 12 flagged genes, yielding an alternative 110-gene score. For this sensitivity analysis, the KMO–KYNU score and analytic sample were unchanged. Sensitivity estimates and confidence intervals were interpreted descriptively in relation to the primary estimate, without treating the alternative specifications as additional confirmatory tests.

After the primary analysis, cell-type enrichment estimates were obtained from the harmonized HiTDiP metadata released by Erady et al. (2026; Zenodo v2, doi:10.5281/zenodo.17087021). The seven xCell-derived scores represented B cells, CD4+ T cells, CD8+ T cells, monocytes, natural killer cells, eosinophils and neutrophils (Aran et al., 2017). Records were matched by unique GEO sample accession with verification of age, sex, batch and MDD status. The main model was refitted on the complete matched subset and then extended by all seven continuous enrichment scores, standardized within that subset. Original molecular-score scaling and covariate coding were retained. The same HC3 inference was used. Gene-symbol overlap was assessed against the 489 published xCell signatures. These scores are not measured cell fractions, and the adjustment was exploratory. Two additional post-primary checks used the frozen 126 MDD observations: an unadjusted IFN-γ score × GAD model, and a hierarchical IFN-γ score × GAD × batch model with all lower-order terms, age and sex. All exploratory intervals and P values are descriptive.

### 2.7. Model diagnostics and visualization

The primary model was checked for full rank. Residual-versus-fitted and normal quantile–quantile plots were examined, together with score distributions by diagnostic subgroup. Leverage exceeding 2p/n (where p is the model rank and n is the number of observations), Cook’s distance exceeding 4/n, and absolute standardized residuals exceeding 3 were used as indicators for diagnostic review (Bollen and Jackman, 1985; Cook, 2000). The primary interaction was also recalculated in leave-one-out analyses, omitting one participant at a time. Observations satisfying technical inclusion criteria were not removed on the basis of model residuals or influence alone.

For visualization, group-specific adjusted fitted values were calculated from the primary model across the intersection of the observed IFN-γ score ranges in the two MDD groups. Predictions were evaluated at the primary MDD mean age, female sex, and batch 1, with pointwise 95% confidence bands for the estimated conditional mean based on the HC3 covariance matrix. Individual adjusted outcome values were calculated by adding each participant’s model residual to the fitted value obtained at these reference covariates while preserving the participant’s observed IFN-γ score and GAD status. A forest plot was constructed to visualize the adjusted group-specific slopes, the primary interaction estimate, and other selected regression coefficients with their corresponding 95% HC3 confidence intervals. For visualization of the sensitivity analyses, archived unrounded subgroup slope estimates and their 95% HC3 confidence intervals were plotted.

### 2.8. Software and reproducibility

Analyses were conducted in R version 4.6.2 on 64-bit Windows, using affy (1.90.0), affyPLM (1.88.0), hgu133plus2cdf (2.18.0), hgu133plus2probe (2.18.0), hgu133plus2.db (3.13.0), AnnotationDbi (1.74.0), msigdbr (26.1.1), and sandwich (3.1-3). The technically motivated revised statistical analysis plan documented the outcome and the primary and sensitivity models. This was a retrospective secondary analysis; no prospective registration or independently verified date of final plan approval is claimed. The final inclusion manifest, gene and probe-set rosters, technical screening results, score-level analytic data, fitted model objects, numerical outputs, software session information, and executable score-level statistical verification code are provided with the reproducibility materials. Supplementary Data S1 contains the kynurenine probe audit, S2 the IFN-γ reference and selected probe rosters, and S3 the cohort manifest and documented QC decisions. The reported primary and secondary regression analyses and designated sensitivity and diagnostic summaries were independently recomputed from the exported analytic data using Python with NumPy (2.3.5) and SciPy (1.17.0). A separate raw CEL replay in the recorded R environment reconstructed the primary, strict and unrestricted RMA matrices and frozen score definitions, primary HC3 coefficients, four single-probe-pair interactions and independent-normalization interaction estimates. MAS5 detection was checked on all 192 arrays for the 19 candidate kynurenine probes and on the primary 189-array cohort for the 122 selected IFN-γ probes. Probe-level QC metrics and ranks were recomputed on all 192 arrays, and eight signed spatial residual maps were regenerated. Numerical comparisons used absolute tolerance 10⁻⁶ for score and model values and exact equality for detection counts and ranks. The local CEL checksums, replay results, and plots are available in Supplementary Data S4. Supplementary Data S5 contains the matched cell-enrichment analysis and S6 the additional exploratory model estimates. The replay used fixed rosters and does not constitute a full independent reconstruction of the original feature-selection and exclusion decisions.

Figure 1 and Supplementary Figure S3 were generated from the archived numerical data using Python with NumPy (2.3.5), pandas (2.2.3), SciPy (1.17.0), Matplotlib (3.10.8), and Pillow (12.3.0). ChatGPT (OpenAI) assisted in developing and refining the plotting scripts. The plotted participant-level observations, regression coefficients, and confidence intervals were verified against the archived analytical outputs. No underlying data or statistical estimates were altered through generative image editing.

**Figure 1.**
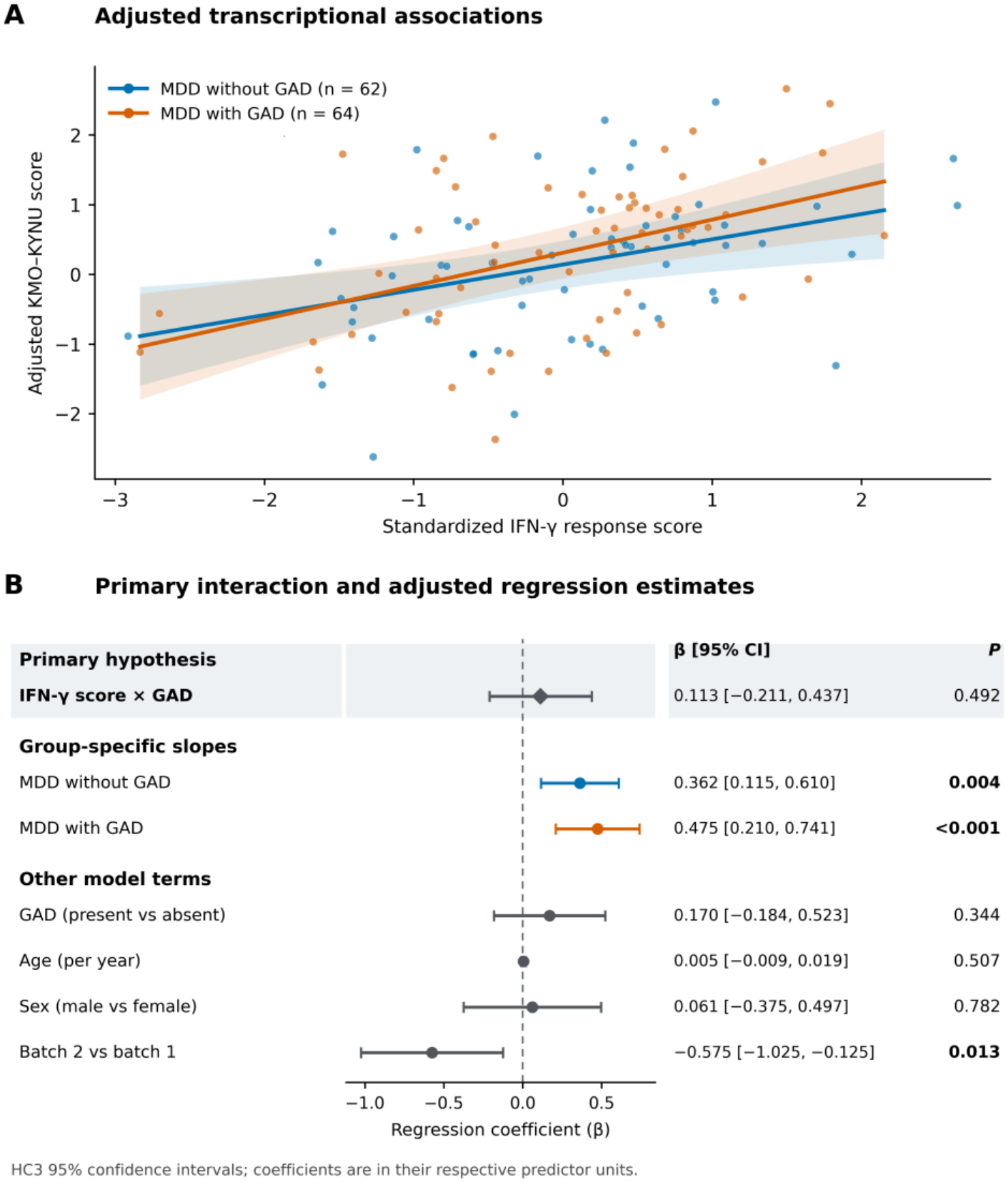
Adjusted immune–kynurenine transcriptional associations in major depressive disorder and assessment of generalized anxiety disorder-related effect modification. (A) Associations between the standardized interferon-γ (IFN-γ) response score and the adjusted kynurenine 3-monooxygenase–kynureninase (KMO–KYNU) transcriptional score in participants with major depressive disorder (MDD) with and without generalized anxiety disorder (GAD). Each point represents one participant (n = 126). Regression lines represent estimated conditional means at the primary MDD sample mean age, female sex, and batch 1. Shaded regions indicate pointwise 95% confidence intervals based on heteroscedasticity-consistent type 3 (HC3) covariance estimates. Individual outcome values were adjusted to the reference covariates by adding model residuals to the corresponding reference predictions. Regression lines and confidence bands are restricted to the overlapping observed IFN-γ score range. (B) Forest plot of the primary IFN-γ score × GAD interaction, adjusted group-specific slopes, and selected covariate coefficients. Points represent regression coefficients (β), horizontal bars indicate 95% HC3 confidence intervals, and the vertical dashed line indicates zero. Positive associations were observed in participants without GAD (P = 0.004) and with GAD (P < 0.001). The primary interaction was not statistically significant (P = 0.492). Coefficients are expressed in their respective predictor units.

### 2.9. Ethical considerations and data availability

This study used existing publicly available expression data and accompanying sample-level metadata. The original investigators reported ethics approval and written informed consent (Leday et al., 2018). No new participants were recruited, contacted, or sampled for this secondary analysis. The source expression data and metadata are publicly accessible through NCBI GEO under accession GSE98793 (https://www.ncbi.nlm.nih.gov/geo/query/acc.cgi?acc=GSE98793). The frozen analytical scripts, sample inclusion manifest, transcriptional score tables, probe annotations, technical audits, figure source materials, and executed verification outputs are deposited in Zenodo (Tanaka et al., 2026), version 1.1.0 (https://doi.org/10.5281/zenodo.25049502). Access to the deposited files is temporarily restricted pending confirmation of the applicable data redistribution permissions. The HiTDiP cell-enrichment metadata are available at https://doi.org/10.5281/zenodo.17087021.

## 3. Results

### 3.1. Quality control and cohort characteristics

Of the 192 deposited whole-blood arrays, the final QC manifest identified six arrays for exclusion or additional sensitivity analysis. Three arrays with substantial spatial abnormalities were excluded, leaving 189 individuals in the primary reference cohort, including 63 healthy controls, 62 participants with major depressive disorder (MDD) without an anxiety disorder, and 64 with MDD and comorbid GAD. The strict quality-control (QC) cohort included 186 individuals after exclusion of the three additional flagged arrays. All 192 arrays were retained for the unrestricted sensitivity analysis. The primary MDD regression sample comprised 126 participants, with 63 in each processing batch; no additional participants were excluded because of missing model variables. Recalculation reproduced the archived RLE and NUSE summaries and ranks. Signed residual maps of the three excluded arrays revealed a localized central abnormality, a prominent upper-edge band, and a lower-edge abnormality, respectively. These retrospective observations support the recorded exclusions; no cohort membership was changed (Supplementary Data S3).

Mean age was approximately 52 years in each of the three groups, and women comprised 74.6– 75.8% of each group. Both standardized transcriptional scores showed considerable interindividual variability and overlapping distributions across the diagnostic groups, with group-specific means close to zero (Table 1; Supplementary Figure S3A,B). Healthy controls contributed to score standardization but not to the primary MDD regression.

**Table 1.**
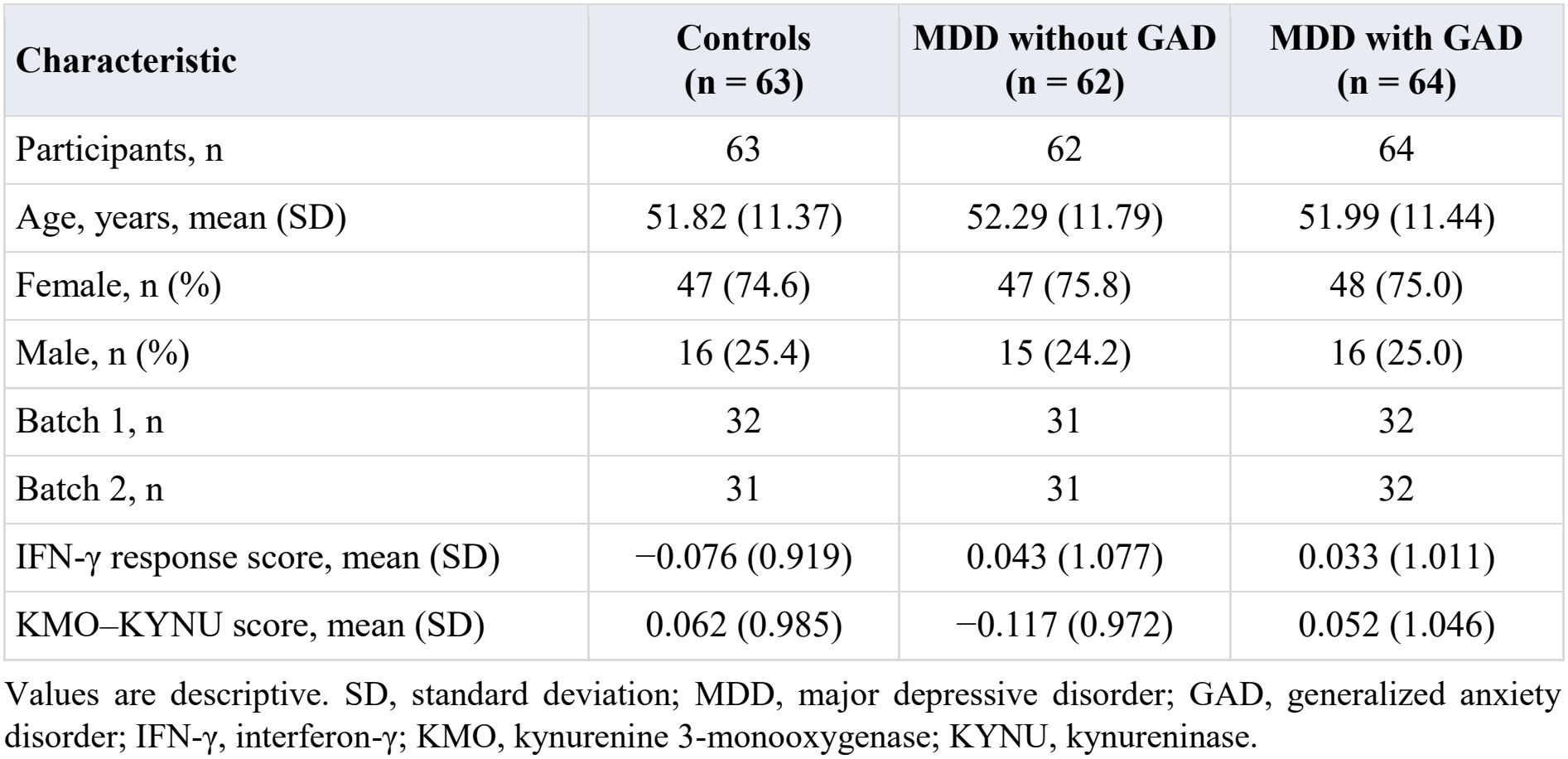
Characteristics of the primary quality-controlled reference cohort.

| **Characteristic** | **Controls<br>(n = 63)** | **MDD without GAD<br>(n = 62)** | **MDD with GAD<br>(n = 64)** |
|---|---|---|---|
| Participants, n | 63 | 62 | 64 |
| Age, years, mean (SD) | 51.82 (11.37) | 52.29 (11.79) | 51.99 (11.44) |
| Female, n (%) | 47 (74.6) | 47 (75.8) | 48 (75.0) |
| Male, n (%) | 16 (25.4) | 15 (24.2) | 16 (25.0) |
| Batch 1, n | 32 | 31 | 32 |
| Batch 2, n | 31 | 31 | 32 |
| IFN-γ response score, mean (SD) | −0.076 (0.919) | 0.043 (1.077) | 0.033 (1.011) |
| KMO–KYNU score, mean (SD) | 0.062 (0.985) | −0.117 (0.972) | 0.052 (1.046) |

Values are descriptive. SD, standard deviation; MDD, major depressive disorder; GAD, generalized anxiety disorder; IFN-γ, interferon-γ; KMO, kynurenine 3-monooxygenase; KYNU, kynureninase.

### 3.2. Technical performance of the transcriptional scores

Technical screening of 19 probe sets representing eight candidate kynurenine pathway genes supported retention of two probe sets each for KMO and KYNU (Supplementary Data S1). Both retained KMO probe sets were detected in all 192 arrays. Each of the retained KYNU probe sets was called Present in 191 of 192 arrays (99.5%). Batch-specific Spearman correlations between retained probes were 0.508 and 0.629 for KMO and 0.756 and 0.843 for KYNU (batches 1 and 2, respectively). The remaining six genes were not included because of inadequate detectability or target-specificity concerns. Of particular note, IDO1 exhibited limited and batch-dependent probe-set detectability, despite its established role in IFN-γ-responsive tryptophan metabolism. Consequently, IDO1 was not retained for the kynurenine transcriptional outcome, whereas KMO and KYNU were sufficiently detectable for analysis. These technical findings do not establish differential expression or the absence of biological induction of the excluded genes.

For the IFN-γ response signature, removal of IDO1 left 199 of the 200 Hallmark reference genes. Annotation filtering yielded 384 probe sets representing 191 genes; 260 probe sets representing 154 genes passed the detection criterion in both batches. Combined genomic and complementary DNA sequence screening retained 189 probe sets representing 122 distinct genes (Supplementary Data S2). One representative was selected per gene, with no detected qualifying off-target match in any selected probe set. Twelve genes were flagged for low within-gene probe concordance in at least one batch, leaving 110 genes in the alternative signature. No KMO or KYNU gene was included in either IFN-γ signature. All 19 archived kynurenine-probe MAS5 counts were reproduced exactly. All 122 selected IFN-γ probe detection percentages were reproduced after using the original 189-array denominator (maximum absolute discrepancy 4.26 × 10⁻¹⁴ percentage points). The three RMA replays reproduced the designated score and regression outputs within numerical tolerance (Supplementary Data S4).

### 3.3. Association of the IFN-γ response score with the KMO–KYNU score

The primary IFN-γ response score × GAD interaction was positive but not statistically significant (β = 0.113, HC3 standard error = 0.164, 95% confidence interval (CI) −0.211 to 0.437, P = 0.492; Table 2). Thus, the data did not establish a difference in slopes between the two MDD subgroups. The adjusted slope was 0.362 (95% CI 0.115 to 0.610, P = 0.004) among participants without GAD and 0.475 (95% CI 0.210 to 0.741, P < 0.001) among those with GAD. Higher IFN-γ response scores were associated with higher KMO–KYNU scores in each subgroup. The adjusted fits and their pointwise confidence bands are shown in Figure 1A, and the group-specific slopes, interaction estimate, and other selected regression coefficients are presented in Figure 1B. The coefficient for batch 2 relative to batch 1 was −0.575 (95% CI −1.025 to −0.125, P = 0.013). Full coefficients are provided in Table 2.

**Table 2.** Primary multivariable regression and adjusted group-specific slopes (n = 126).

| **Term or contrast** | **β** | **HC3 SE** | **95% CI** | **P value** |
|---|---|---|---|---|
| Intercept | 0.140 | 0.173 | −0.202 to 0.481 | 0.420 |
| IFN-γ response score | 0.362 | 0.125 | 0.115 to 0.610 | 0.004 |
| GAD (present vs absent) | 0.170 | 0.178 | −0.184 to 0.523 | 0.344 |
| Age (per year) | 0.005 | 0.007 | −0.009 to 0.019 | 0.507 |
| Sex (male vs female) | 0.061 | 0.220 | −0.375 to 0.497 | 0.782 |
| Batch 2 vs batch 1 | −0.575 | 0.227 | −1.025 to −0.125 | 0.013 |
| IFN-γ score × GAD | 0.113 | 0.164 | −0.211 to 0.437 | 0.492 |
| Slope: MDD without GAD | 0.362 | 0.125 | 0.115 to 0.610 | 0.004 |
| Slope: MDD with GAD | 0.475 | 0.134 | 0.210 to 0.741 | <0.001 |

Dependent variable: standardized KMO–KYNU score. Reference groups: MDD without GAD, female sex, and batch 1. Age was centered at the primary MDD sample mean. HC3, heteroscedasticity-consistent type 3; SE, standard error; CI, confidence interval. Two-sided P values. The interaction is the primary contrast; the subgroup slopes are linear contrasts from the same model. Abbreviations: MDD, major depressive disorder; GAD, generalized anxiety disorder; IFN-γ, interferon-γ; KMO, kynurenine 3-monooxygenase; KYNU, kynureninase.

### 3.4. Gene-specific secondary analyses

The interaction coefficients for the individual KMO and KYNU gene scores were 0.120 (95% CI −0.208 to 0.447, unadjusted P = 0.471) and 0.046 (95% CI −0.353 to 0.445, unadjusted P = 0.820), respectively. Neither reached statistical significance after Holm adjustment for the two gene-specific interaction tests (adjusted P = 0.941 for both; Table 3).

**Table 3.** Secondary gene-specific and sensitivity analyses of the IFN-γ score × GAD interaction.

| **Analysis** | **n** | **β** | **95% CI** | **P value** | **Holm P** |
|---|---|---|---|---|---|
| KMO gene outcome | 126 | 0.120 | −0.208 to 0.447 | 0.471 | 0.941 |
| KYNU gene outcome | 126 | 0.046 | −0.353 to 0.445 | 0.820 | 0.941 |
| Strict QC, primary RMA | 123 | 0.110 | −0.243 to 0.464 | 0.537 | n/a |
| Strict cohort, separate RMA | 123 | 0.110 | −0.239 to 0.460 | 0.534 | n/a |
| All arrays, separate RMA | 128 | 0.144 | −0.176 to 0.464 | 0.375 | n/a |
| 110-gene IFN-γ signature | 126 | 0.109 | −0.217 to 0.435 | 0.510 | n/a |
| 205307_s_at + 210663_s_at | 126 | 0.194 | −0.136 to 0.523 | 0.246 | n/a |
| 211138_s_at + 210663_s_at | 126 | 0.136 | −0.207 to 0.479 | 0.434 | n/a |
| 205307_s_at + 217388_s_at | 126 | 0.064 | −0.266 to 0.394 | 0.702 | n/a |
| 211138_s_at + 217388_s_at | 126 | 0.014 | −0.324 to 0.352 | 0.936 | n/a |
| Batch 1 only | 63 | −0.080 | −0.502 to 0.342 | 0.707 | n/a |
| Batch 2 only | 63 | 0.649 | −0.345 to 1.643 | 0.196 | n/a |

All estimates are IFN-γ score × GAD interaction coefficients. Holm correction was applied only to the two secondary gene-specific interaction tests; sensitivity analyses are descriptive. Separate RMA analyses reconstructed the scores within the indicated reference cohort. Probe-pair labels identify KMO and KYNU probe sets, respectively. RMA, robust multi-array average; QC, quality control; CI, confidence interval. Additional abbreviations: IFN-γ, interferon-γ; GAD, generalized anxiety disorder; MDD, major depressive disorder; KMO, kynurenine 3-monooxygenase; KYNU, kynureninase; n/a, not applicable.

### 3.5. Sensitivity analyses and between-batch consistency

The interaction estimate changed little when all flagged arrays were excluded using primary normalization and scoring (β = 0.110, 95% CI −0.243 to 0.464, P = 0.537). Separate normalization and score reconstruction of the strict and unrestricted cohorts yielded β = 0.110 (95% CI −0.239 to 0.460, P = 0.534) and β = 0.144 (95% CI −0.176 to 0.464, P = 0.375), respectively. The alternative 110-gene IFN-γ signature yielded a similar estimate (β = 0.109, 95% CI −0.217 to 0.435, P = 0.510). All four single-probe-pair specifications gave positive interaction estimates (range 0.014 to 0.194), with confidence intervals spanning zero (Table 3).

The interaction estimates in the batch-stratified models differed in direction and magnitude: −0.080 (95% CI −0.502 to 0.342, P = 0.707) in batch 1 and 0.649 (95% CI −0.345 to 1.643, P = 0.196) in batch 2. The adjusted subgroup slopes also differed between batches, with substantially wider confidence intervals in batch 2 (Figure 2A; Table S1). These estimates were imprecise, and neither batch-specific interaction reached statistical significance. The positive pooled interaction therefore was not consistently reproduced in direction across the batches.

**Figure 2.**
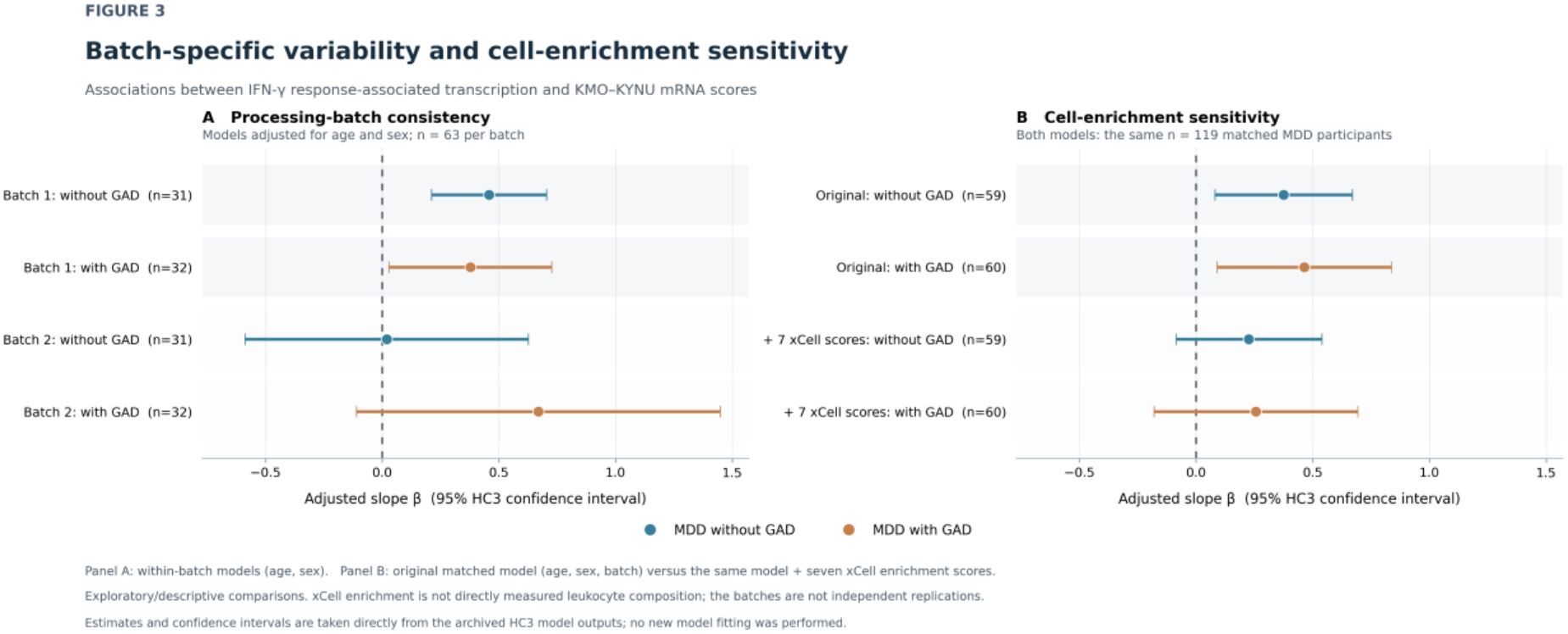
Batch-specific variability and cell-enrichment sensitivity of immune–kynurenine transcriptional associations. (A) Associations between the standardized interferon-γ (IFN-γ) response score and the standardized KMO–KYNU transcriptional score among participants with major depressive disorder (MDD), stratified by processing batch and comorbid generalized anxiety disorder (GAD). Each batch-specific regression included 63 participants with MDD and was adjusted for age and sex; the subgroup counts were 31 without GAD and 32 with GAD in each batch. (B) Associations within the matched subset of 119 participants with MDD (59 without GAD and 60 with GAD) before and after exploratory adjustment for seven xCell-derived cell-enrichment scores. Both matched models adjusted for age, sex, and processing batch; the extended model additionally adjusted for enrichment of B cells, CD4+ T cells, CD8+ T cells, monocytes, natural killer cells, eosinophils, and neutrophils. Points indicate adjusted subgroup slopes and horizontal lines indicate 95% confidence intervals from heteroscedasticity-consistent type 3 (HC3) covariance estimates. The vertical dashed line marks a slope of zero. Both panels present descriptive sensitivity analyses, not independent replications or additional confirmatory tests. xCell enrichment scores are transcriptome-derived indices rather than directly measured leukocyte fractions; slope attenuation does not establish a causal cellular mechanism. KMO, kynurenine 3-monooxygenase; KYNU, kynureninase.

The exploratory crude interaction was 0.084 (95% CI −0.246 to 0.414; P = 0.616). In the hierarchical batch model, the three-way interaction estimate for batch 2 relative to batch 1 was 0.712 (95% CI −0.326 to 1.751; P = 0.177). The estimate remains too imprecise to establish a systematic difference in GAD-related effect modification between batches (Table S2; Supplementary Data S6).

Cell-type enrichment data were available for 119 of the 126 MDD participants (59 without an anxiety disorder, 60 with GAD). The matched original-covariate model gave an IFN-γ score × GAD interaction of 0.088 (95% CI −0.333 to 0.510; P = 0.679). After adjustment for all seven xCell enrichment scores, the interaction was 0.030 (95% CI −0.367 to 0.427; P = 0.880).

Estimated slopes decreased from 0.375 to 0.226 (95% CI −0.086 to 0.539) without anxiety and from 0.464 to 0.256 (95% CI −0.180 to 0.693) with GAD. Both adjusted intervals included zero (Figure 2B; Supplementary Data S5). Omitting the sparse monocyte enrichment covariate in a diagnostic fit gave a similar interaction (β = 0.040, 95% CI −0.356 to 0.436). All these comparisons were exploratory (Table S2).

### 3.6. Model diagnostics and influence analysis

The primary model was full rank. The residual-versus-fitted plot showed some curvature, and the normal quantile–quantile plot showed modest departures from the reference line (Supplementary Figure S4A,B). Six observations exceeded the leverage threshold of 2p/n, and five exceeded the Cook’s distance threshold of 4/n. Maximum leverage and Cook’s distance were 0.215 and 0.077, respectively. No standardized residual exceeded 3 in absolute magnitude (maximum 2.591). Across the 126 leave-one-out refits, the median interaction estimate was 0.113 and the estimates ranged from 0.056 to 0.166. All 126 were positive, indicating that the direction of the pooled estimate was not dependent on any single participant. This stability did not resolve the uncertainty of the primary interaction.

## 4. Discussion

### 4.1. Principal findings

In this secondary analysis of whole-blood transcriptomic data, the IFN-γ response signature was positively associated with a two-gene score representing KMO and KYNU in individuals with major depressive disorder (MDD), both with and without comorbid GAD. Although the estimated slope was numerically greater in the comorbid group, the primary interaction estimate was imprecise (β = 0.113, 95% confidence interval [CI] −0.211 to 0.437; P = 0.492). The primary test therefore provided insufficient evidence that GAD modifies the association; it did not establish equivalence of the slopes. The interval remains compatible with differences in either direction, including differences of potentially meaningful magnitude. Positive subgroup slopes should not be interpreted as evidence of a GAD-specific effect.

The direction of the pooled interaction was relatively insensitive to changes in array inclusion, probe selection, normalization and individual observation removal. However, batch-specific estimates differed in both direction and magnitude (Figure 2A). Together, these findings identify a candidate association between immune response-related and kynurenine pathway-related transcription in the pooled MDD cohort, while leaving its reproducibility across batches and its modification by GAD unresolved. In the matched cell-enrichment subset, the positive subgroup slopes attenuated after additional adjustment, further qualifying interpretation of the pooled association (Figure 2B).

### 4.2. Biological interpretation of immune and kynurenine transcriptional coupling

The kynurenine pathway provides a biochemical route through which immune responses can influence tryptophan metabolism (Chehadi et al., 2026; Murata et al., 2026; Platten et al., 2019; Tanaka and Vécsei, 2025; Tsuji et al., 2023). IFN-γ can induce indoleamine 2,3-dioxygenase 1 (IDO1), facilitating formation of kynurenine. IDO1-mediated tryptophan catabolism can also exert immunoregulatory effects, linking interferon-responsive metabolism to immune-cell function (Mándi and Vécsei, 2012). KMO subsequently converts kynurenine to 3-hydroxykynurenine, whereas KYNU catalyzes hydrolysis of 3-hydroxykynurenine to 3-hydroxyanthranilic acid and can also convert kynurenine to anthranilic acid (Lemes et al., 2026; Platten et al., 2019; Zhao et al., 2022). These reactions contribute to downstream metabolite formation through pathways that include quinolinic acid synthesis (Figure 3). KMO and KYNU were retained in the present study because their expression could be assessed with technically supported probes (Lemes et al., 2026; Teunis et al., 2025). Although IDO1 is an established IFN-γ-responsive enzyme, its limited and batch-dependent detectability in the present whole-blood microarray dataset prevented its reliable inclusion in the kynurenine transcriptional outcome. This finding should not be interpreted as evidence against IFN-γ-induced IDO1 expression, which varies according to cellular context. The restriction to KMO and KYNU therefore reflects technical suitability rather than selective biological activation of these enzymes (Jones et al., 2015). Their combined expression captures only part of the pathway and cannot establish redistribution of substrate away from kynurenic acid formation or toward quinolinic acid production (Anderson et al., 2022; Murata et al., 2026).

**Figure 3.**
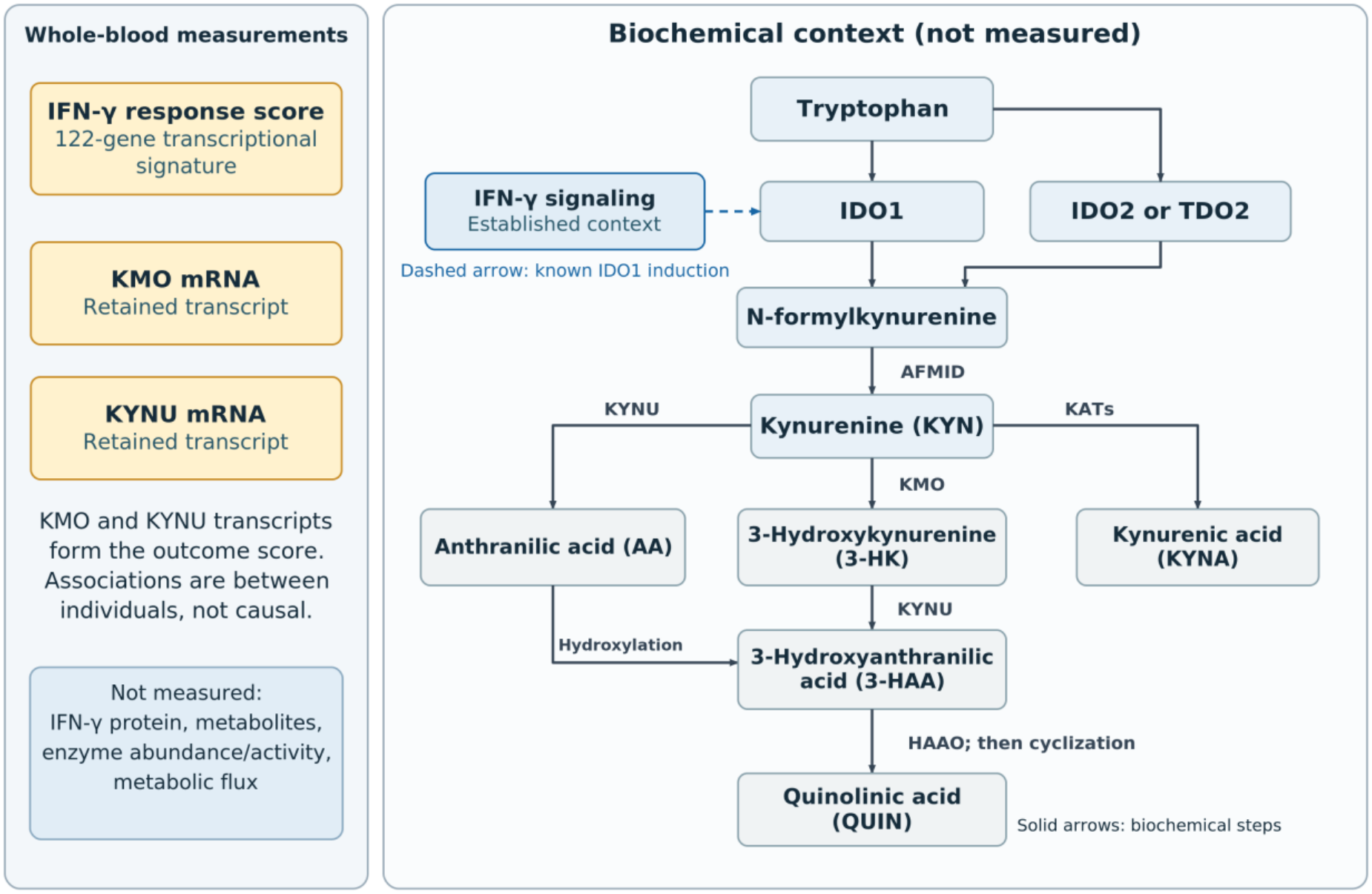
Conceptual framework linking IFN-γ-response-associated transcription to kynurenine pathway metabolism. Yellow boxes identify the IFN-γ response score (derived from 122 genes) and the KMO and KYNU transcripts assessed in this study. The separate biochemical panel illustrates selected reactions involving tryptophan, kynurenine and downstream metabolites. The dashed blue arrow denotes the established biological induction of IDO1 by IFN-γ, not a regulatory effect measured or inferred from the transcriptional score. IDO2 and TDO2 are shown separately as alternative enzymes catalyzing the initial oxidation of tryptophan. Solid arrows denote biochemical transformations; the conversion of 3-hydroxyanthranilic acid to quinolinic acid involves HAAO-mediated formation of an intermediate followed by spontaneous cyclization. Metabolite concentrations, circulating IFN-γ, enzyme protein abundance, catalytic activity and metabolic flux were not measured. The diagram does not establish pathway activation or causal regulation. The initial schematic was created using ChatGPT image generation (OpenAI; model version not recorded) and subsequently redrawn with explicitly specified biochemical connections. Abbreviations: AFMID, arylformamidase; HAAO, 3-hydroxyanthranilate 3,4-dioxygenase; IDO, indoleamine 2,3-dioxygenase; IFN-γ, interferon-γ; KATs, kynurenine aminotransferases; KMO, kynurenine 3-monooxygenase; KYNU, kynureninase; TDO2, tryptophan 2,3-dioxygenase.

Experimental work in human peripheral blood mononuclear cells provides a biological basis for examining these associations. Jones et al. (2015) observed increased KMO expression in IFN-γ-stimulated monocytes, with corresponding changes in downstream kynurenine metabolites (Jones et al., 2015). The same study found that lymphocytes did not show the equivalent pattern of enzyme induction and that KMO expression increased over time even without IFN-γ exposure. These observations leave room for indirect regulation involving substrate availability or other inflammatory signals (Badawy, 2017; Jones et al., 2015). An analysis of interferon-α-stimulated macrophage transcriptional profiles also identified increases in KMO and KYNU expression in human monocyte-derived macrophages (Ahmed et al., 2018). The latter finding concerns type I interferon signaling rather than IFN-γ and illustrates that the two enzymes can be associated with more than one immune response program (Regan et al., 2018).

The present results demonstrate interindividual covariation between the IFN-γ-response-associated and KMO–KYNU transcriptional scores, but do not establish coordinated regulation or its direction (Anderson et al., 2022). The IFN-γ response score represents a selected set of genes associated with an interferon response; it does not measure IFN-γ protein concentration, receptor activation or a cytokine-specific signaling flux (Anderson et al., 2022; Murata et al., 2026). Overlapping transcriptional responses to several inflammatory stimuli and differences in leukocyte populations may contribute to the score (Anderson et al., 2022; Aso et al., 2019). Moreover, neither IDO1 nor the outcome genes KMO and KYNU were included in the final predictor signature (Teunis et al., 2025; Yao et al., 2026). This avoids direct overlap of these measured transcripts between the predictor and outcome, although it cannot remove biological or technical sources of correlation (Murata et al., 2026; Teunis et al., 2025).

### 4.3. Relationship to previous depression studies

The original investigation of GSE98793 and a second depression cohort identified reproducible differences in immune-related blood gene expression, including joint variation in innate- and adaptive-immune transcription (Leday et al., 2018). The authors also reported an association between their composite immune expression measure and anxiety comorbidity in the independent Janssen–Brain Resource Company cohort. Their measure and comparison differ from the present IFN-γ-by-GAD interaction for nonoverlapping kynurenine-related transcripts. The two findings therefore address different questions. In a more recent analysis incorporating GSE98793, Chaturvedi and Singh (2026) reported associations between an inferred endothelial signature and gene modules related to vascular and interferon-associated processes (Chaturvedi and Singh, 2026). The present work addresses a distinct question within the deposited cohort: whether individual variation in an IFN-γ response signature is associated with the expression of two downstream kynurenine pathway enzymes and whether this association differs according to GAD comorbidity. Comparisons with analyses of GSE98793 are informative but cannot be considered independent replication because of the shared data source.

Of particular relevance, Hughes et al. (2012) measured circulating inflammatory mediators and whole-blood expression of several kynurenine pathway enzymes in MDD (Hughes et al., 2012). Despite higher inflammatory markers, they detected no significant case-control differences in KMO or KYNU expression or in several kynurenine metabolites. Their observations need not conflict with a positive within-MDD transcriptional association. A relationship between two molecular variables across individuals does not imply that either variable is elevated in cases relative to controls. This distinction may help explain why disease-associated mean expression and immune-metabolic covariation can yield different conclusions. The present study was not designed to test whether such covariation is specific to MDD or altered relative to healthy individuals.

Human studies involving metabolite measurements offer additional context. Raison et al. (2010) found that patients receiving IFN-α for hepatitis C had higher circulating and cerebrospinal fluid kynurenine concentrations, with central kynurenine and quinolinic acid concentrations related to depressive symptoms (Raison et al., 2010). Haroon et al. (2020) reported associations between inflammatory markers and peripheral and central kynurenine metabolites in patients with depression (Haroon et al., 2020). These findings provide evidence that inflammation and kynurenine metabolism can be related in human disease, including at the level of the central nervous system. Nevertheless, the cytokine exposure in the hepatitis C study differs from the endogenous immune-response variation examined here, and neither study validates the two-gene blood transcriptional score as a surrogate for brain metabolite concentrations. The peripheral transcriptional association identified here does not establish changes in central kynurenine metabolism or neural circuit function; these relationships require independent biochemical and functional measurements.

### 4.4. Interpretation of generalized anxiety comorbidity

Comorbid anxiety remains a plausible source of variation in immune biology among patients with depression (Breeze et al., 2024; Hole et al., 2025; Vinkers et al., 2021). In the Netherlands Study of Depression and Anxiety, Gaspersz et al. (2017) found that anxious distress in MDD was associated with greater stimulated innate cytokine production capacity, whereas basal inflammatory markers were not significantly elevated (Gaspersz et al., 2017b). Anxious distress and diagnosed GAD are overlapping but distinct clinical constructs, and cytokine production after stimulation is different from resting whole-blood transcript abundance. The absence of a statistically significant GAD interaction in the present study does not contradict those findings.

A categorical GAD diagnosis may not fully capture the dimensional heterogeneity of anxiety-related phenotypes (Gaspersz et al., 2017b; Hole et al., 2025). Symptom intensity, duration, worry, autonomic arousal and sleep disturbance may have distinct physiological correlates, including autonomic and immune-related measures (Battaglia et al., 2024b; Milaneschi et al., 2021; Vogelzangs et al., 2016). In a separate experimental context, stimulation of the pre-supplementary motor area improved action inhibition during emotional stimuli (Battaglia et al., 2024a). Heterogeneity of depression severity and treatment exposure could further obscure any difference between the two groups (Gaspersz et al., 2017b; Vinkers et al., 2021). Conversely, the positive subgroup slopes may reflect an immune-related process shared by patients with MDD regardless of GAD status (Hole et al., 2025; Tesfaye et al., 2026). The current confidence interval does not allow discrimination between these explanations. A diagnosis-by-signature interaction remains a testable hypothesis for an independently recruited cohort, preferably with dimensional anxiety assessments and a prespecified effect size of interest (Gaspersz et al., 2017a; Gaspersz et al., 2017b; Renna et al., 2018).

The comparison should also be interpreted in light of the diagnostic composition of the two groups (Gaspersz et al., 2017b; Hou et al., 2017; Wang et al., 2022). Participants with comorbid GAD were compared with individuals with MDD without a diagnosed anxiety disorder. Consequently, the observed contrast cannot isolate biological features attributable specifically to GAD from those associated with anxiety comorbidity more broadly (Gaspersz et al., 2017b; Hole et al., 2025; Hou et al., 2017). The available analytic metadata did not establish whether other anxiety disorders were excluded in the MDD+GAD group, and harmonized anxiety-severity measures were not available for adjustment.

### 4.5. Robustness and between-batch variability

The interaction estimate remained positive in all 126 leave-one-out refits and under the strict quality-control definition, separate normalization of the strict and unrestricted cohorts, an alternative 110-gene IFN-γ response signature and all four single-probe-pair specifications (Aybey et al., 2025). Thus, the sign of the pooled estimate was not attributable to one individual or one of the examined technical choices (Akgüller et al., 2026; Bhuyain and Chowdhury, 2026). None of these checks established a statistically significant GAD interaction, and because they reuse the same participants they do not constitute independent confirmation (Sun et al., 2026a; Zhao et al., 2020). The gene-specific KMO and KYNU interaction tests likewise provided no evidence of effect modification after adjustment for multiple testing (Bhuyain and Chowdhury, 2026; Sun et al., 2026a; Talbot and Ke, 2026).

Between-batch results qualified the apparent stability of the pooled estimates (Aguirre-Larracoechea et al., 2026; Anderson et al., 2026). The interaction was −0.080 in batch 1 and 0.649 in batch 2; the confidence intervals were wide, especially in the latter (Aguirre-Larracoechea et al., 2026; Ghosh et al., 2026). Batch 1 contained positive subgroup slopes, whereas the slope in participants without GAD was close to zero in batch 2 (Sun et al., 2026a). The batch-specific slopes are displayed in Figure 2A. A batch indicator in the primary regression adjusts for an additive shift in the outcome but does not eliminate batch-related differences in slope, variance or expression measurement properties (Guo, 2024; Leek et al., 2010). The origin of the heterogeneity is unknown and could involve technical effects, differences in the sampled participants or random variation (Leek et al., 2010; Talbot and Ke, 2026). The stratified fits are descriptive. The exploratory three-way interaction also had a broad interval spanning zero; neither analysis establishes systematic batch-related effect modification (Sun et al., 2026a; Talbot and Ke, 2026; Zhao et al., 2020). This limitation argues against treating the pooled point estimates as a universally reproducible relationship (Jiang et al., 2026; Leek et al., 2010; Zhao et al., 2020).

### 4.6. Strengths and limitations

A strength of the analysis was the explicit definition of the primary interaction estimand, rather than inference from separate subgroup P values (Nieuwenhuis et al., 2011). Raw array data were independently quality controlled, and selection of the expression probes relied on detectability and sequence specificity instead of their associations with clinical status. Restriction to a technically defensible outcome reduced the risk of interpreting poorly measured kynurenine genes. Adjustment for age, sex and batch, heteroscedasticity-consistent standard errors, and the examination of normalization and influence provided further safeguards. The archived cohort and feature definitions supported successful raw CEL-to-score replay and score-level statistical reproduction. Recomputed technical QC metrics and residual maps support the recorded inclusion decisions, but the original sequence-screening and final QC decision chronology cannot be fully reconstructed from surviving records. Analytical validity on another platform remains untested.

Several limitations deserve attention. First, this was a cross-sectional analysis of a single publicly available cohort, and only 126 individuals with MDD contributed to the primary model. Interaction estimates are uncertain at this sample size. The two processing batches cannot substitute for independently sampled populations. The primary quality-controlled cohort also differs from the sample retained in the original publication; the absence of an available individual-array exclusion roster prevents direct reproduction of that analytic population. Subgroup-specific sampling and selection effects remain possible. Although the six final array decisions are documented, the precise transition from the exploratory review priorities to the final flag list cannot be reconstructed from the available records.

Second, whole blood contains variable mixtures of immune cells (Shen-Orr et al., 2010). The observed association may arise from coordinated regulation within cells, differences in the relative abundance of cells expressing both sets of transcripts, or both. A recent harmonized blood-transcriptome mega-analysis of depression that accounted for sample cellular composition identified relatively few reproducible gene-level differences and implicated lymphoid populations (Erady et al., 2026). This illustrates why cell composition is important when interpreting peripheral transcriptional findings. The matched exploratory xCell adjustment attenuated both subgroup slopes, suggesting that cell composition or shared transcriptomic information may contribute. The matched-model slopes are displayed in Figure 2B. The seven directly corresponding xCell signature sets contained 14 of the 122 IFN-γ genes and neither KMO nor KYNU; across all 489 published signatures, 62 of the 122 genes and both outcome genes occurred. This symbol-level overlap does not reproduce the exact deconvolution procedure, and enrichment estimates from the same bulk expression profiles cannot be treated as independently measured counts (Aran et al., 2017). Seven participants lacked matched enrichment data, disproportionately from batch 1, and the matched sample may not be representative. No cell-intrinsic or causal mechanism can be inferred; direct leukocyte measurements remain needed. The absence of harmonized adjustment for body mass index, smoking, medications, symptom severity and other clinical or metabolic determinants leaves residual confounding possible. Conditioning on MDD may also induce associations through selection into the case population (Elwert and Winship, 2014).

Third, the 122-gene IFN-γ response score is a technically filtered subset of the reference Hallmark gene set. Its equivalence to the complete response signature has not been established. The KMO–KYNU score represents expression of only two genes; other relevant pathway enzymes were excluded for technical reasons. Their exclusion limits pathway coverage rather than implying biological irrelevance. Transcript levels do not necessarily determine corresponding protein abundance, enzyme kinetics, substrate availability or metabolic flux (Vogel and Marcotte, 2012). No cytokine protein, kynurenine metabolite or functional assay was available for concurrent validation, and peripheral gene expression is not a direct measure of brain metabolism. Finally, modest departures from the linear regression assumptions and between-batch inconsistency limit the interpretation of the conditional average slopes. Robust standard errors address heteroscedasticity, but they do not correct model misspecification or unmeasured confounding (King and Roberts, 2015).

### 4.7. Implications and future research

The immediate priority is independent replication of the same transcriptional association and interaction, with locked gene definitions, appropriate cross-platform mapping and prospective sample-size planning based on a scientifically meaningful slope difference. Broader recruitment should include MDD with and without GAD, GAD without MDD, and healthy individuals. This design would allow evaluation of whether the association is specific to depression, shared across diagnostic groups or related to dimensional symptom variation (Tanaka, 2025a). Replication across independently collected cohorts and standardized processing would also clarify whether the batch-dependent pattern reported here reflects measurement variability or biological heterogeneity (Leek et al., 2010).

Future studies could distinguish cell-population effects from within-cell transcriptional regulation by combining direct leukocyte counts with sorted-cell or single-cell transcriptomic measurements (Shen-Orr et al., 2010). Concurrent assessment of circulating IFN-γ and related cytokines, together with targeted mass spectrometry of tryptophan and kynurenine metabolites, including 3-hydroxykynurenine, 3-hydroxyanthranilic acid, kynurenic acid and quinolinic acid, would help determine whether the observed transcriptional associations correspond to measurable biochemical changes (Juhász et al., 2026). Measuring KMO and KYNU proteins and activity would help determine whether the transcriptional association has functional consequences. Longitudinal sampling could assess whether within-person changes in immune responses precede changes in kynurenine metabolism or symptom burden. Such work is needed before considering the score for biomarker development or treatment stratification (Tanaka, 2025b; Verhoeven et al., 2024).

## 5. Conclusion

In this cohort, IFN-γ-response-associated transcription was positively associated with KMO–KYNU expression in both MDD subgroups, but the analysis provided insufficient evidence that GAD modified this association (interaction β = 0.113, 95% CI −0.211 to 0.437; P = 0.492). Exploratory adjustment for transcriptome-derived cell-type enrichment attenuated the subgroup associations, while batch-specific estimates showed considerable variability. By examining interindividual covariation between predefined immune-response and kynurenine enzyme expression scores, this study complements conventional differential-expression analyses without establishing pathway activation or causal regulation. Independent replication incorporating measured leukocyte composition, kynurenine metabolites, and detailed anxiety phenotyping is needed to determine the biological and potential clinical relevance of this association.

## Data Availability

The original whole-blood microarray data and accompanying metadata are publicly available through NCBI Gene Expression Omnibus under accession GSE98793 (https://www.ncbi.nlm.nih.gov/geo/query/acc.cgi?acc=GSE98793). The analytical scripts, sample inclusion manifest, transcriptional score tables, probe annotations, technical audits, figure source materials, and executed verification outputs are deposited in Zenodo, version 1.1.0 (https://doi.org/10.5281/zenodo.25049502). Access to the deposited files is temporarily restricted pending confirmation of the applicable data redistribution permissions. The external HiTDiP cell-enrichment metadata are available at https://doi.org/10.5281/zenodo.17087021.

https://doi.org/10.5281/zenodo.25049502

https://doi.org/10.5281/zenodo.17087021

## Abbreviations

AADAT: aminoadipate aminotransferase
CI: confidence interval
GAD: generalized anxiety disorder
GEO: Gene Expression Omnibus
HAAO: 3-hydroxyanthranilate 3,4-dioxygenase
HC3: heteroscedasticity-consistent type 3
IDO1/IDO2: indoleamine 2,3-dioxygenase 1/2
IFN-γ: interferon-γ
KMO: kynurenine 3-monooxygenase
KYNU: kynureninase
MAS5: Microarray Suite 5.0
MDD: major depressive disorder
MSigDB: Molecular Signatures Database
NUSE: normalized unscaled standard error
QC: quality control
QPRT: quinolinate phosphoribosyltransferase
RLE: relative log expression
RMA: robust multi-array average
TDO2: tryptophan 2,3-dioxygenase.

## Author contributions (CRediT)

Conceptualization, M.T., V.E.V., R.C., and S.M.B.; methodology, M.T. and V.E.V.; software, M.T.; formal analysis, M.T.; investigation, M.T. and V.E.V.; data curation, M.T.; validation, M.T. and V.E.V.; visualization, M.T.; writing – original draft, M.T.; writing – review and editing, M.T., V.E.V., R.D., K.P.S., A.B., S.B., S.F., S.M.H., E.L.G., A.C.A., E.F.B.C., K.Q., T.P.-C., M.H.H., M.A.M., L.V., R.C., and S.M.B.; supervision, L.V., R.C., and S.M.B.; project administration, M.T. and S.M.B.; funding acquisition, M.T. and S.B. All authors have read and approved the final version of the manuscript.

---

Supplementary Data S1–S6 (separate electronic supporting files):

**Supplementary Data S1.** Kynurenine-pathway probe annotation, detectability, and specificity audit of 19 probe sets across eight candidate genes.

**Supplementary Data S2.** IFN-γ response reference gene set, technical selection records, selected 122-gene probe roster, and alternative 110-gene signature.

**Supplementary Data S3.** 192-array accession-level cohort manifest, primary/strict QC decisions, and individual transcriptional scores for the 189-array primary cohort.

**Supplementary Data S4.** QC metrics, raw CEL replay, probe-detection verification, statistical reproducibility scripts, and model outputs.

**Supplementary Data S5.** Exploratory matched xCell-enrichment dataset and covariate-adjusted sensitivity analyses for 119 MDD participants.

**Supplementary Data S6.** Additional exploratory crude and IFN-γ response score × GAD × batch interaction models and archived coefficients.

## Declaration of generative AI and AI-assisted technologies in the manuscript preparation process

During manuscript preparation, the authors used ChatGPT (OpenAI) to assist with language editing, manuscript organization, clarification of scientific descriptions, and development of reproducible data-visualization code. The tool was also used to generate initial versions of conceptual pathway illustrations; the revised figures were redrawn from explicitly specified biochemical relationships. The authors are responsible for the accuracy, integrity and originality of the manuscript and all figures.

