## Supplementary Material (Figures S1-S4 and Tables S1-S2) for "Immune–Kynurenine Transcriptional Coupling in Major Depressive Disorder With and Without Generalized Anxiety Disorder: A Whole-Blood Transcriptomic Analysis"

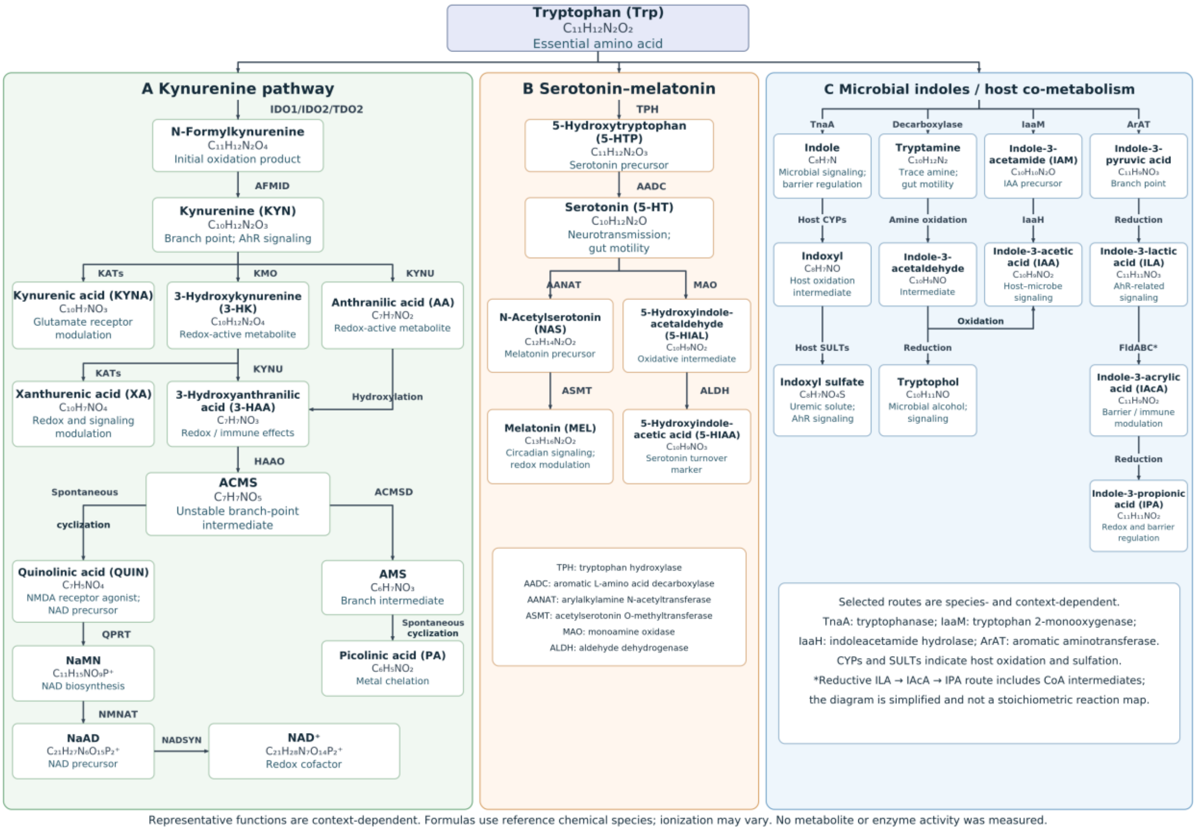


**Figure S1. Major pathways of tryptophan metabolism and representative metabolites.** (A) The kynurenine pathway, including the branches leading to kynurenic acid, xanthurenic acid, picolinic acid and de novo NAD biosynthesis. (B) Serotonin–melatonin synthesis and serotonin degradation through 5-hydroxyindoleacetaldehyde to 5-hydroxyindoleacetic acid. (C) Selected microbial indole pathways and host-mediated transformations. The reductive microbial route to indole-3-propionic acid is simplified; CoA intermediates are not shown. Molecular formulas refer to representative chemical species and do not imply their predominant protonation state in vivo. Functions are illustrative and context-dependent. The schematic provides biochemical context; metabolite concentrations, enzyme activities and metabolic fluxes were not measured in this study. Based in part on Tanaka et al. (2024), with modifications and extensions. The initial schematic was generated using ChatGPT image generation (OpenAI; model version not recorded) and subsequently redrawn with explicitly specified biochemical connections. Abbreviations: ACMS, 2-amino-3-carboxymuconate-6-semialdehyde; ACMSD, ACMS decarboxylase; AMS, 2-aminomuconate-6-semialdehyde; AhR, aryl hydrocarbon receptor; AFMID, arylformamidase; HAAO, 3-hydroxyanthranilate 3,4-dioxygenase; KATs, kynurenine aminotransferases; KMO, kynurenine 3-monooxygenase; KYNU, kynureninase; NaMN, nicotinate mononucleotide; NaAD, nicotinate adenine dinucleotide; NAD, nicotinamide adenine dinucleotide; NADSYN, NAD synthetase;

NMNAT, nicotinamide mononucleotide adenylyltransferase; NMDA, N-methyl-D-aspartate; QPRT, quinolinate phosphoribosyltransferase.

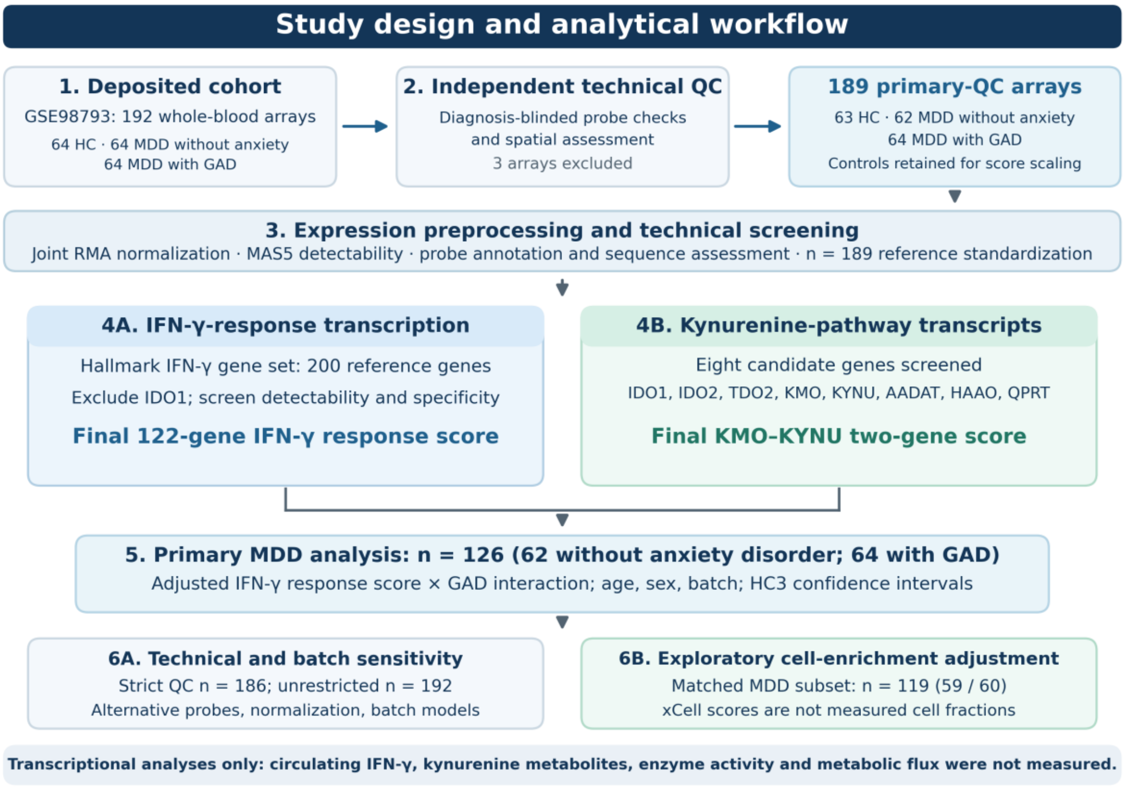



**Figure S2. Study design and analytical workflow.** Whole-blood microarray data and participant metadata were retrieved from GEO accession GSE98793 (192 deposited arrays: 64 healthy controls, 64 participants with major depressive disorder [MDD] without a diagnosed anxiety disorder, and 64 with MDD and comorbid generalized anxiety disorder [GAD]). Independent technical quality control excluded three arrays, leaving 189 for normalization and score standardization. Candidate probes were screened for the Hallmark interferon-γ (IFN-γ) response signature and eight kynurenine-pathway genes (IDO1, IDO2, TDO2, KMO, KYNU, AADAT, HAAO, and QPRT). Technical screening yielded two nonoverlapping transcriptional scores comprising 122 IFN-γ response-associated genes and an equally weighted KMO–KYNU composite. The primary regression included 126 participants with MDD and tested the IFN-γ score × GAD interaction after adjustment for age, sex, and processing batch. Sensitivity analyses assessed alternative quality-control, probe-selection, normalization, and batch-specific models. Exploratory cell-enrichment adjustment included 119 matched participants with MDD. Healthy controls contributed to score standardization but not the primary regression. xCell enrichment estimates were derived from transcriptomic data rather than measured leukocyte proportions. Circulating IFN-γ, kynurenine metabolites, enzyme activity, and metabolic flux were not measured.

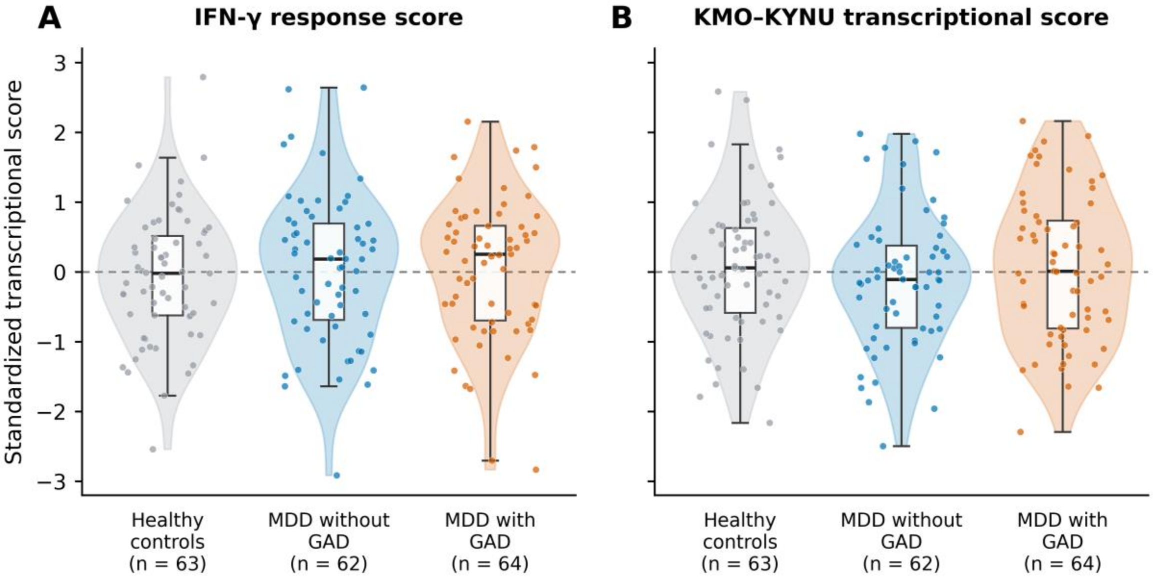



**Figure S3. Distribution of immune and kynurenine-related transcriptional scores across diagnostic groups.** (A) Standardized 122-gene interferon-γ (IFN-γ) response score. (B) Standardized two-gene kynurenine 3-monooxygenase–kynureninase (KMO–KYNU) transcriptional score. Violin plots show kernel density estimates, individual points represent participants, and embedded box plots indicate medians and interquartile ranges. Whiskers extend to observations within 1.5 times the interquartile range. Horizontal dashed lines indicate zero on the standardized scale. Both scores were standardized across the primary quality-controlled reference cohort comprising healthy controls (n = 63), participants with major depressive disorder without an anxiety disorder (n = 62), and participants with major depressive disorder and comorbid generalized anxiety disorder (n = 64). Distributions are presented descriptively without formal between-group hypothesis testing. MDD, major depressive disorder; GAD, generalized anxiety disorder.

| Batch and group | $\beta$ | 95% CI | P value |
| --- | --- | --- | --- |
| Batch 1, MDD without GAD | 0.458 | 0.211 to 0.704 | <0.001 |
| Batch 1, MDD with GAD | 0.378 | 0.030 to 0.727 | 0.034 |
| Batch 2, MDD without GAD | 0.020 | −0.587 to 0.627 | 0.947 |
| Batch 2, MDD with GAD | 0.669 | −0.110 to 1.449 | 0.091 |

**Table S1. Adjusted group-specific slopes by processing batch.** Each batch-specific regression included 63 participants with MDD and was adjusted for age and sex. Slopes were estimated from the corresponding model using HC3 covariance estimates. These comparisons assess internal consistency. Abbreviations: MDD, major depressive disorder; GAD, generalized anxiety disorder; HC3, heteroscedasticity-consistent type 3.

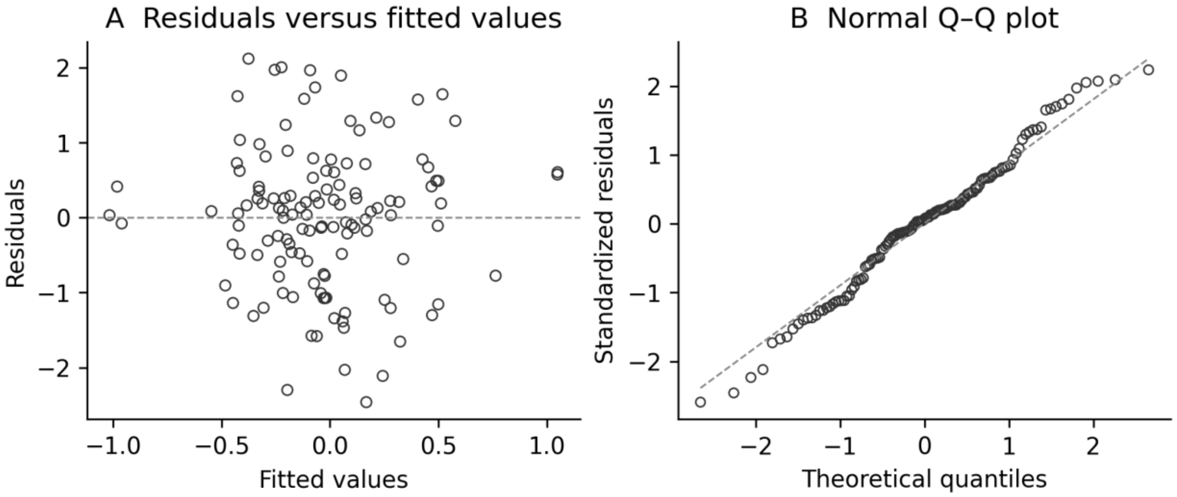


**Figure S4. Primary regression diagnostics.** (A) Residuals plotted against fitted values for the primary MDD regression ($n = 126$). The dashed line marks zero residual. (B) Normal quantile–quantile plot of standardized residuals, with a reference line through the first and third quartiles ($n = 126$). Abbreviation: MDD, major depressive disorder.

| Model | Contrast | n | $\beta$ | 95% CI | P |
|---|---|---|---|---|---|
| Crude interaction | IFN-$\gamma$ × GAD | 126 | 0.084 | −0.246 to 0.414 | 0.616 |
| Batch three-way interaction | IFN-$\gamma$ × GAD × batch | 126 | 0.712 | −0.326 to 1.751 | 0.177 |
| Primary (reference) | IFN-$\gamma$ × GAD | 126 | 0.113 | −0.211 to 0.437 | 0.492 |
| Primary (reference) | Slope without anxiety | 126 | 0.362 | 0.115 to 0.610 | 0.004 |
| Primary (reference) | Slope with GAD | 126 | 0.475 | 0.210 to 0.741 | $<0.001$ |
| Matched original | IFN-$\gamma$ × GAD | 119 | 0.088 | −0.333 to 0.510 | 0.679 |
| Matched original | Slope without anxiety | 119 | 0.375 | 0.081 to 0.669 | 0.013 |
| Matched original | Slope with GAD | 119 | 0.464 | 0.090 to 0.837 | 0.016 |
| Matched xCell 7 | IFN-$\gamma$ × GAD | 119 | 0.030 | −0.367 to 0.427 | 0.880 |
| Matched xCell 7 | Slope without anxiety | 119 | 0.226 | −0.086 to 0.539 | 0.154 |
| Matched xCell 7 | Slope with GAD | 119 | 0.256 | −0.180 to 0.693 | 0.246 |

**Table S2. Exploratory covariate, batch and cell-enrichment sensitivity estimates.** HC3 intervals and two-sided nominal P values. Frozen scores and original coding were retained. The batch three-way model includes all constituent lower-order terms plus age and sex. Matched original and matched xCell models use the same 119 participants; the full primary model is included for reference. These are post-primary exploratory comparisons, not additional confirmatory hypothesis tests. Abbreviations: HC3, heteroscedasticity-consistent type 3; IFN-$\gamma$, interferon-$\gamma$; GAD, generalized anxiety disorder; MDD, major depressive disorder; xCell, transcriptome-derived cell-type enrichment method.
